# Co-design and rationale of the ‘CardioCharge’ digital health intervention for a nationwide, hybrid effectiveness-implementation trial

**DOI:** 10.64898/2026.12.28.26371653

**Authors:** Myron Anthony Godinho, Oliver Archer, Anushriya Pant, Rahul Sathiaraj, Anupama Balasuriya Indrawansa, Jaiden Choy, Clara K. Chow

## Abstract

Text message interventions improve cardiovascular risk factors after hospital discharge, but a programme developed in one setting rarely transfers unchanged to health services that differ in population, disease burden, health literacy and models of care. We describe the co-design of the CardioCharge programme, a post-discharge text messaging intervention adapted from a single-site predecessor for evaluation in a nationwide, multi-site, hybrid type II effectiveness-implementation trial across several metropolitan and regional Australian hospitals, nationwide.

We used a participatory, three-phase approach based on the Generative Co-Design Framework for Healthcare Innovation. In the pre-design phase, we profiled the demographic and cardiovascular characteristics of each site’s catchment and site teams completed a needs-assessment questionnaire. In the co-design phase, site-team members attended a two-day workshop to adapt programme content and implementation strategies to local models of care; the message bank was then revised against current clinical guidelines and tested with community members and patients, who rated messages for clarity and usefulness. In the finalisation phase, site teams member-checked the localised programme before translation, platform programming and operational testing.

Site catchments varied widely in age structure, sociodemographic characteristics, and cardiovascular burden. Metropolitan sites prioritised multilingual resources and specialist content; regional sites prioritised connectivity, transport, medication supply and culturally safe engagement. Site feedback produced modular disease-specific message streams, professionally translated content, flexible scheduling rules and locally branded welcome videos, while a predefined 75:25 ratio of original to new messages preserved fidelity to the evidence-based core. Consumer testing flagged relevant messages for revision, chiefly for tone, content and usefulness.

A structured, fidelity-preserving co-design process can adapt a digital health intervention for delivery across heterogeneous health services. The approach provides a replicable template for preparing digital interventions for multi-site implementation trials.

**Author summary for Lay people (non-technical):** After a hospital stay for a heart condition, many people struggle to keep up the medicines, diet, exercise and other habits that protect their heart. Regular text messages can help, but a programme that works in one hospital may not suit another, because patients, languages, health needs and ways of delivering care differ from place to place. Before testing a text message programme in hospitals across Australia, we worked with the people who would use and deliver it to adapt it for each setting. We reviewed local health information, surveyed and met with hospital teams, and asked patients and members of the public to review the messages. Their feedback shaped messages tailored to people’s specific heart conditions, content translated into commonly spoken languages, flexible message timing, and materials branded for each hospital. Patients and community members also helped us improve the tone, clarity and usefulness of the messages. We kept the core programme the same everywhere, so that it can be fairly tested and scaled. We hope our approach helps others adapt digital health programmes to suit different communities without losing what makes them work.

## Introduction

Text Message Interventions (TMIs) are recognized to address modifiable risk factors for cardiovascular disease (CVD) by providing health advice and educational information/support though short message service (SMS) [1]. TMIs have been shown to address blood pressure control [2], smoking cessation [3], diabetes self-management, physical activity, medication adherence, among other important cardiovascular risk factors [1]. Unlike smartphone app–based interventions, TMIs are globally ubiquitous and accessible via any functional phone, thus allowing them to scale easily and rapidly, while bridging geographical, financial, and cultural access barriers to health care and, thus, maximise population health benefits [4–6].

Clinician researchers at **Westmead Applied Research Centre (WARC)** and the University of Sydney have collaborated to develop the ‘DigiCuris’ system which comprises an algorithm-driven text message management engine that has been used to deliver various health-focused TMIs to in-need populations across the Greater Sydney area. Using this core infrastructure, several research projects and clinical trials have since demonstrated that clinician-led and co-designed digital support programs can provide **localised, customised, and personalised** support to people living with various cardiometabolic and other chronic disease conditions to improve their risk factors and health outcomes [7–13].

**The HeartHealth program** was one such TMI delivered to all patients after discharge from the Westmead Hospital Cardiology department [14–16]. Building on the success of this post-discharge program, the CardioCharge trial aims to scale up the implementation of a similar TMI to Cardiology departments across cities, regional towns and rural sites across all Australian states and territories. The trial will test both effectiveness and implementation using a hybrid effectiveness-implementation (Type II) design. However, considering the varying characteristics and attributes of populations at participating trial sites, it was recognised that some degree of site-specific localisation would be necessary. Indeed, a systematic review that examined the development of TMIs for CVD found that preliminary work routinely involved “consultation with experts, users, or other stakeholders” as part of the design process [17].

### Rationale

Recognising that populations and their respective cardiovascular health needs differ between sites, this study sought to engage site-based staff, investigators, and consumers in a participatory process to co-design and localise the implementation of the CardioCharge TMI (hereafter referred to as the CardioCharge program) at the different participating trial sites.

### Research aims and objectives

This study aimed to:

1. Co-design, refine, and customise existing post-hospital discharge support TMI program content and modules based on the diverse communities and regions in Australia in which the CardioCharge program would be implemented, with consideration to:
2. Community/population demographics and their respective health needs (i.e. CVD and comorbidities);
3. Sociocultural requirements and preferences;
4. Cardiology department patient load, care demand, and processes; and, 2. Develop localised trial implementation tools for participating trial sites.

## Methods

This study employed participatory design approaches based on the ‘Generative Co-Design Framework for Healthcare Innovation’, a pragmatic, implementation-oriented approach chosen because the intervention had to be adapted for immediate deployment across sites rather than developed de novo.[18] Participants comprised: i) the project team (core project staff); ii) site teams (site investigators, site leads, and staff); and iii) other investigators (subject experts), health counsellors, and consumer groups. The design process was organised in three design phases with tasks and outcomes for each outlined below (Fig 1). Data collected during each phase was utilised in the subsequent phase.

**Fig 1.**
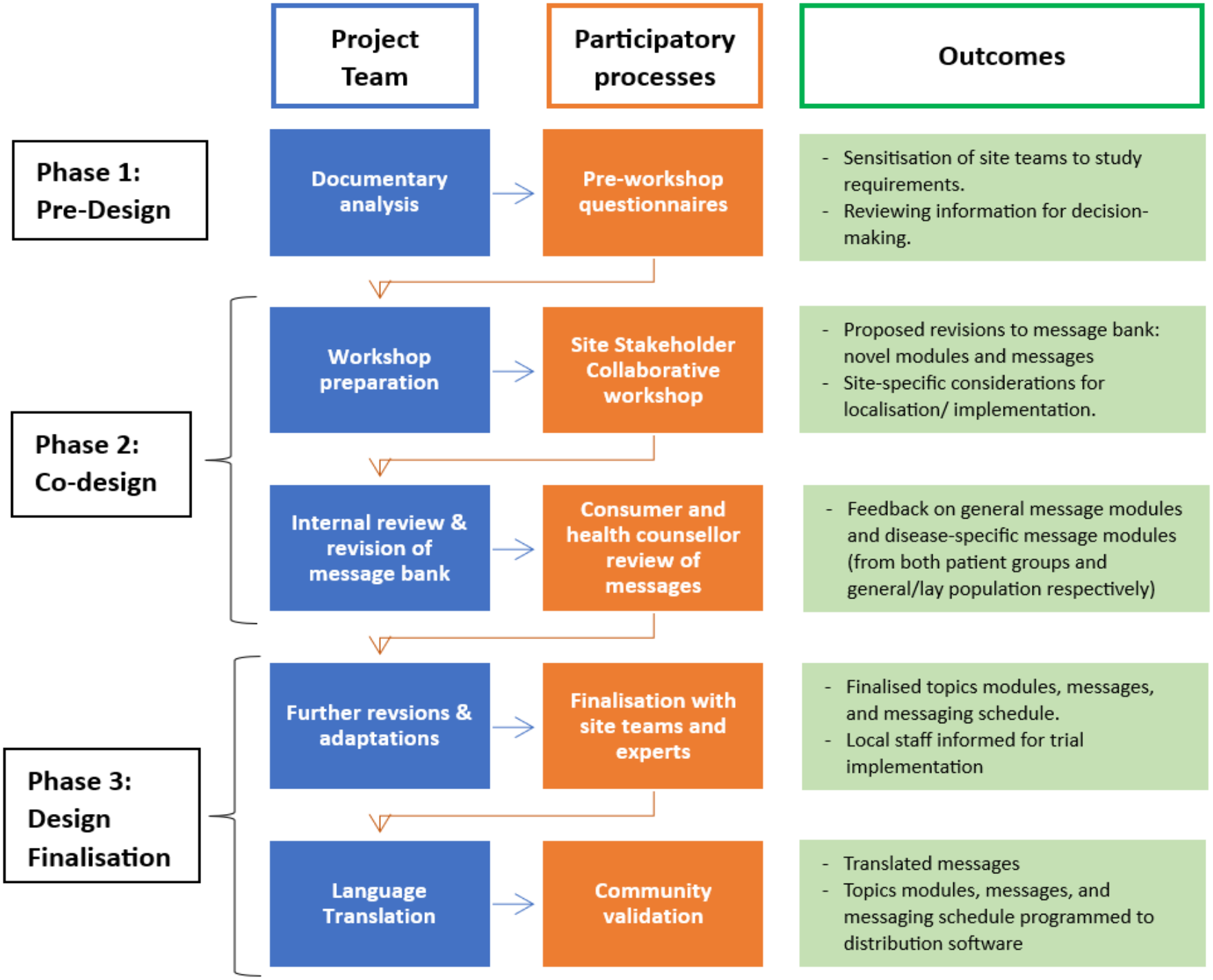
Process for co-design, testing and operationalisation of intervention content

### Research team and reflexivity

The project team comprised clinician-researchers, implementation researchers, health counsellors and content writers based at WARC. The same team developed and operated the predecessor HeartHealth program and leads the CardioCharge trial, and therefore held both prior investment in the message content and an ongoing working relationship with the participating sites. To limit the influence of this position on the co-design, site teams held final approval of the localised modules for their site, and clinicians independent of the content-writing team gave final sign-off on the clinical content of every message. Data collection and analysis for each phase are reported concurrently below.

### Pre-design phase (Phase 1)

The pre-design phase comprised of a **documentary analysis** (desk review) of study context, setting, and demographic data (conducted by the study team); and a questionnaire-based **local needs assessment** by site teams. Site teams were asked to complete questionnaires (sent to participants 2 weeks prior to the codesign workshop) which provided the project team with salient information on their site-specific context, including department throughput and CVD presentations, local stakeholders, regional disease epidemiology, and population characteristics (see S1 Appendix). The questionnaire also sensitised site teams to study requirements and enabled the project team to understand each site context and prepare for the workshop.

### Co-design phase (Phase 2)

#### Collaborative workshop

The co-design phase comprised a 2-day collaborative workshop at WARC with site stakeholders, review and revision of message bank modules and content, and iterative content revision and testing (with in-house health counsellors, patients, and the general public.) The CardioCharge program and trial were detailed to site-based stakeholders (clinicians, clinical trial coordinators, etc.) who were then invited to discuss potential site-specific implementation challenges. Site teams were organised into breakout groups of two similar-context teams (metropolitan or regional/rural), each facilitated by two project-team members (a speaker and a note-taker). This enabled knowledge transfer, peer learning, and rapport-building between and within teams (‘network weaving’) [18–21]. Stakeholders also adapted program content and implementation strategies to local CVD models-of-care, drawing on their expertise in site-specific challenges, patient engagement, and end-user experience [18–21]. Breakout discussions were not audio-recorded; facilitators’ notes were typed into a shared template within 48 hours of the workshop, and survey data were captured and stored in REDCap hosted at the University of Sydney. Completed pre-design questionnaires and facilitators’ notes and content maps from the workshop breakout groups were analysed by MG and RS using deductive content analysis against the topic headings of the workshop proforma, with additional topics raised by sites coded inductively. Coded content was tabulated by site and then collapsed into metropolitan and regional/rural groups. Coding differences were resolved by discussion with a third team member (OA), and the consolidated site summary was returned to site teams for checking in Phase 3.

#### Message content adaptation and development

Facilitated notes and content maps captured during breakout group discussions were reviewed and thematically consolidated by the project team following the workshop, with agreed changes to message content, scheduling, and site-specific additions, and used to drive subsequent revision of the message bank. The total message bank comprised two main groups: A) General Messages, and B) Disease-specific messages. All new or substantially modified messages not drawn from our original banks underwent the same process previously described in message development and review (including clinician and consumer review) [22].

##### General messaging

The original HeartHealth program message content was developed by clinician-researchers and refined with consumer feedback over multiple program life cycles (over the past decade). The research team evaluated this bank against clinical guidelines and refined messages for clinical accuracy and reduced colloquialism, while maintaining an instructional, authoritative tone intended to induce action. This approach was also informed by salient implementation science frameworks (e.g. BCT taxonomy, COM-B model). Each message was refined to comprise of: i) a ‘hook’ at the outset to draw in and engage the reader’s attention; followed by ii) the provision of information linked to the intended program outcome; and lastly, iii) a call to action.

##### Disease-specific messaging

As HeartHealth was a general lifestyle and risk-factor program, post-discharge patients required more clinically oriented messaging. A clinician researcher (OA) evaluated content from other disease-specific programs, selecting relevant messages to form the base of our disease-specific streams. Messaging content was updated where required, to ensure they aligned with (i) current guidelines, and (ii) the key outcomes of the CardioCharge program (i.e. health literacy, medication adherence, self-efficacy and CVD risk factor control). International clinical guidelines used for this purpose addressed post-discharge cardiovascular care [23–28]. Furthermore, expert opinion was also sought for specific additional topics (e.g. Rheumatic Heart Disease (RHD), Spontaneous Coronary Artery Dissection), and consumer groups were consulted for the readability and accessibility of messages and materials.

Central to these messages was providing patients with rich media content (e.g. articles, videos) from trusted government (e.g. the ‘BetterHealth’ channel, Victoria State Government) and non-government sources (e.g. The Australian Heart Foundation) drawn from a resource pool maintained by the WARC research team. External sources were reviewed for alignment with message content, current guidelines, and evidence-based practice, and for appropriateness for a consumer audience.

The order and language of messages was scrutinised to support health literacy and self-efficacy. Initial messages provided definitional and foundational concepts around each disease, and these were progressively and incrementally built upon by maintenance messages intended to ‘nudge’ patients towards interactions with appropriate health practitioner at guideline-directed time intervals [29].

#### Stakeholder testing

The text messages were tested in a two-stage process of: i) consumer review, and ii) clinician review (Fig 2). Prior to consumer testing, messages were screened for overlap with previously approved content using a structured similarity-checking procedure (see S2 Appendix).

**Fig 2.**
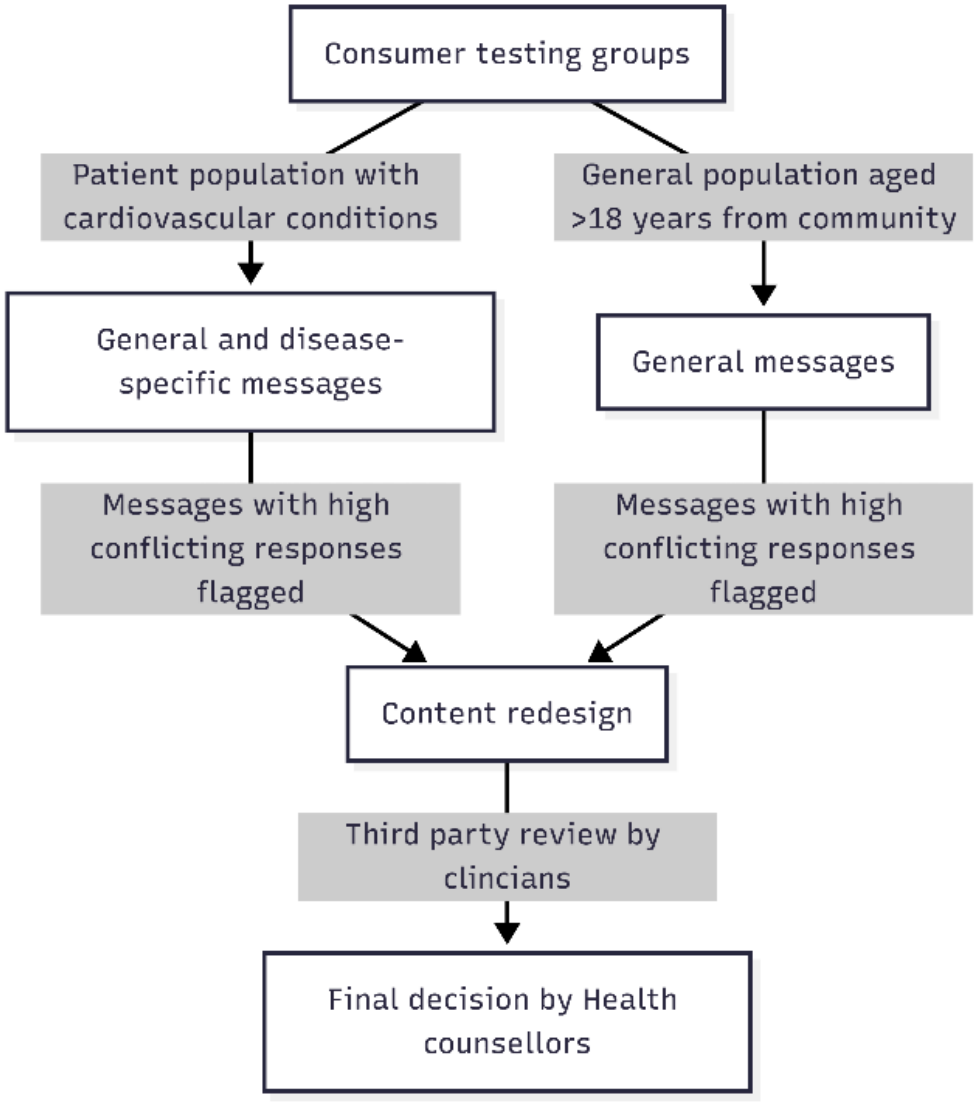
Process for consumer testing of intervention content

Messages underwent iterative review by content writers and field experts (clinicians and public health researchers), followed by consumer and clinical review. Stakeholders assessed message usefulness, readability, and structure. Participants were oriented to the premise and purpose of the survey, and feedback was collected via a 5-point Likert scale (e.g., ‘strongly disagree’ to ‘strongly agree’) in response to a statement. The statements were “Is this message easy to understand?” and “Do you find this message useful?”. Respondents were asked to indicate their level of agreement or disagreement to each statement and a free-text field was available for further feedback. Two consumer groups were sampled so that base messages could be tested for general readability with people who were not necessarily familiar with cardiac care, while condition-specific messages could be tested for relevance with people living with the conditions concerned.

##### General population review

General-population reviewers were reached through staff and personal networks for community distribution of the REDCap link. Inclusion criteria were age over 18 years, English literacy and no involvement in message development. Base messages were randomised into surveys (20-25 messages per survey) and distributed using a REDCap survey link to request feedback on general readability and reflection.

##### Patient population review

Patient reviewers were consecutively approached in the Westmead Hospital cardiology outpatient and inpatient clinics. Inclusion criteria were a current cardiovascular diagnosis, aged over 18 years, English literacy and no prior involvement in message development. All messages (both base and condition-specific) were randomised into surveys (30-35 messages per survey) and messages were reviewed in-person with a research staff member present with the patient. Consumer groups were engaged through the relevant site stakeholders to review readability and cultural appropriateness of the disease-specific messages.

Free-text survey comments from consumer reviewers were grouped inductively by AP into the categories of tonality, message content and usefulness, and Likert responses were summarised descriptively against the pre-specified flagging thresholds. Messages with high conflicting responses or significant feedback during this consumer review were then flagged and revised by content writers. Messages that needed significant changes were then finalised in a feedback loop between content writers and clinical experts. Clinicians provided the final decision on the clinical content and structure of the message. Messages for niche topics (minor disease specific messages) also underwent review by field/subject experts from relevant site teams who requested those messages.

### Finalisation & testing (Phase 3)

We performed member checking with site teams to validate the co-designed localised intervention. The validated message content was then translated by NAATI certified translation services into languages commonly used among site populations, and this was then followed by community validation of translated content. The translated message sets were then uploaded to the digital platform (DigiCuris) and deployment was pilot tested with the site team. The site team provided feedback, requested any further modifications required, and approved the final program modules. During the trial, message delivery fidelity will be tracked using routine DigiCuris logs. Any modifications during trial delivery will be reported in the primary trial publication. Credibility of the co-designed content was supported by member checking with site teams, review by two independent consumer groups, final clinical sign-off independent of the writing team, similarity screening against previously approved content, and the predefined 75%/25% original-to-novel message ratio.

### Ethical approval & Reporting

The trial received ethics approval from the Western Sydney Local Health District Human Research Ethics Committee (reference 2024/ETH02397); site-level governance approvals are obtained at each participating site. Site-team members and consumer reviewers were informed of the purpose of the questionnaire, workshop and message-review surveys; written (electronic) consent was obtained at the outset of each REDCap survey or questionnaire, and verbal consent was obtained from patients who reviewed sample messages in person. Substantive protocol amendments are submitted to the HREC and communicated to participating sites and to the Australian New Zealand Clinical Trials Registry. The intervention that was designed is reported in accordance with the Template for Intervention Description and Replication (TIDieR) checklist, and this study is reported in accordance with the Standards for Reporting Qualitative Research (SRQR) guideline.

## Results

### Documentary analysis

In Phase 1, we conducted a desk review of published material to build demographic and cardiovascular profiles of the Primary Health Networks (PHNs) serviced by the participating trial sites to inform workshop discussion and decision-making. Analysis of Primary Health Network (PHN) data across Australia reveals marked variation in demographic composition and cardiovascular disease (CVD) burden at a regional level (S3 Appendix). The data demonstrates significant differences in population profiles, specifically regarding the proportion of individuals aged 65 or older, Aboriginal and Torres Strait Islander (ATSI) populations, and people born in non-English-speaking (NES) countries. PHNs in the Northern Territory and rural New South Wales showed notably higher proportions of ATSI residents (over 14%), whereas metropolitan PHNs, such as those in Sydney and Melbourne, had a greater prevalence of NES-born populations (above 30% in some areas) [30]. CVD outcomes also varied substantially: premature CVD mortality and circulatory disease admissions were highest in northern and rural PHNs and lowest in advantaged metropolitan PHNs (see S3 Appendix).

### Site feedback summary

The workshop provided trial stakeholders and site teams with an opportunity to discuss the implementation of the CardioCharge program and trial at their respective sites. Sixteen site-team members from 9 sites attended the workshop, comprising 8 cardiologists, 3 clinical trial coordinators, and 5 grant-listed investigators. Discussion was informed by their completed pre-design questionnaires and guided by workshop proformas (see S1 and S4 Appendices, respectively). Resulting data is summarised for metropolitan and rural sites respectively (Table 1). Both metropolitan and rural sites report Acute Coronary Syndrome (ACS) and Heart Failure (HF) as the dominant diagnoses and universally prioritize medication management and adherence.

**Table 1.**
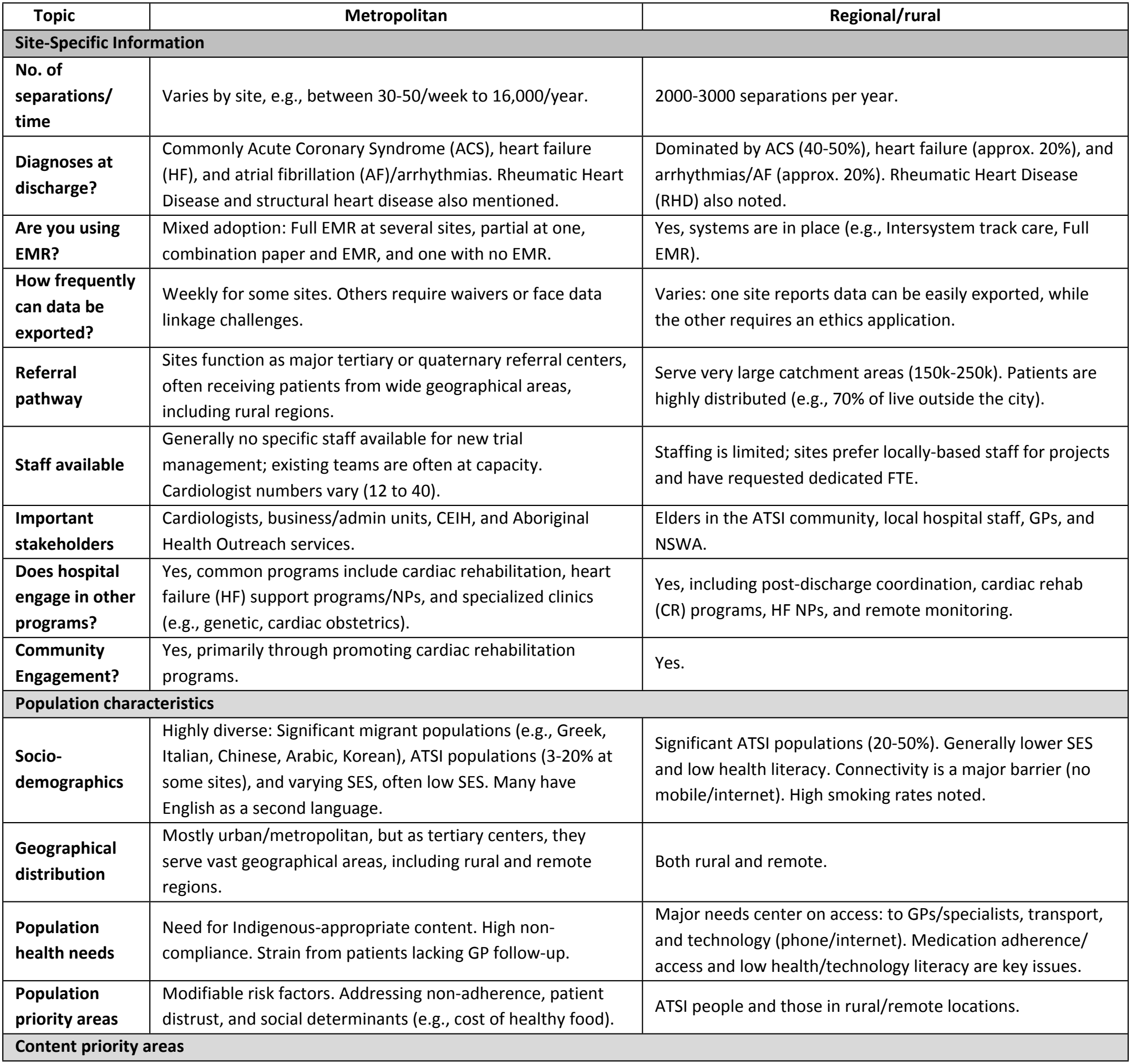
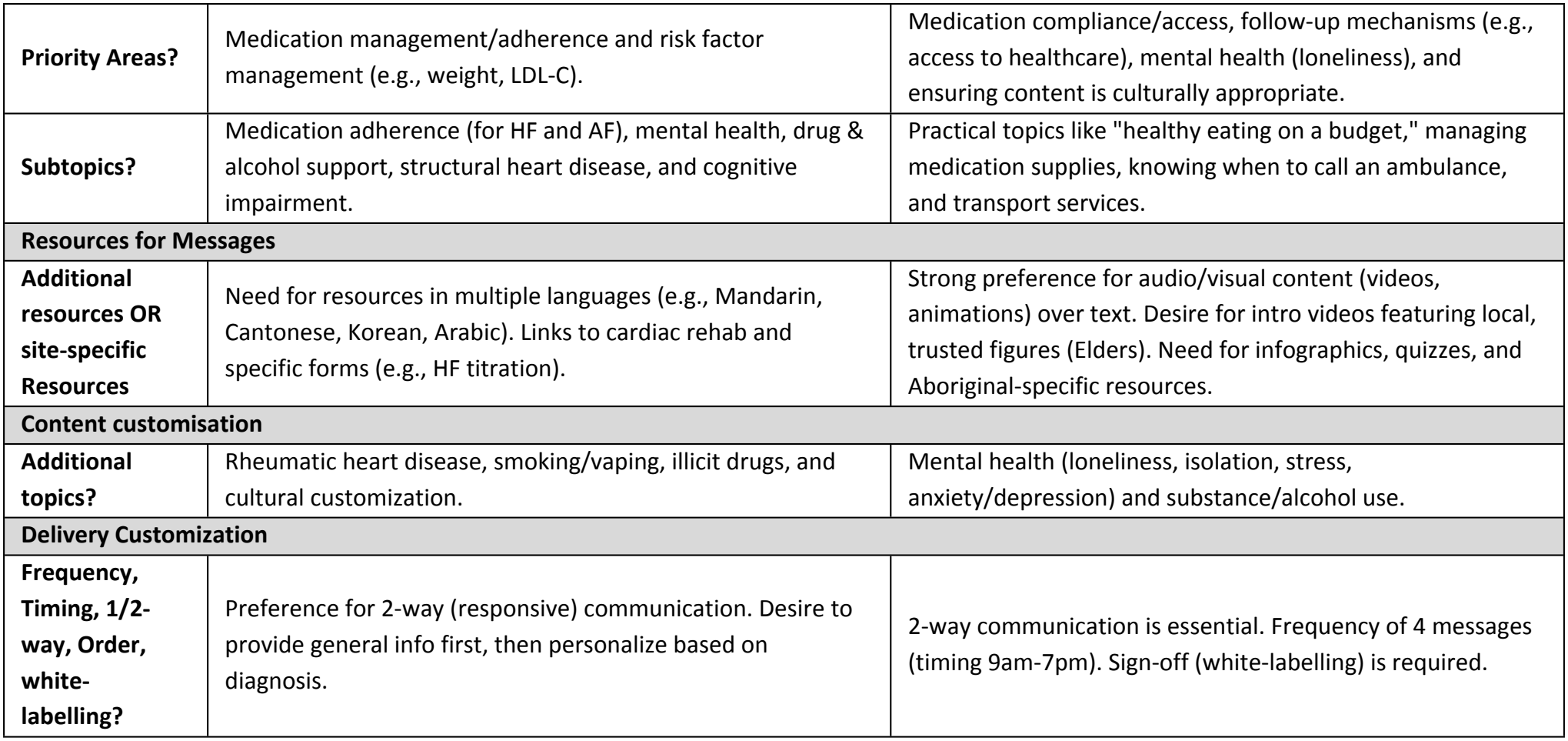
Summary of site feedback by metropolitan and regional/rural sites.

Regarding **population and resource needs**, metropolitan sites emphasized their highly diverse migrant populations, necessitating resources in multiple languages (e.g., Mandarin, Korean, Arabic). Staffing was discussed as a potential operational challenge, given the low staff-patient ratio in these settings. Regional sites were characterised by higher reported concentrations of ATSI populations (20-50%) and reported considerable structural challenges related to connectivity, transport, and low health literacy. Program implementation was discussed as being contingent on securing dedicated, locally-based FTE, and providing culturally-appropriate audio/visual resources that featured trusted local figures (e.g. Elders) to foster engagement.

Regarding **content priorities**, while metropolitan sites focused on specialized topics like structural heart disease, rural content priorities addressed practical issues like medication supply logistics, transport services, and access to follow-up care. Both sites requested two-way (responsive) communication and required official white-labelling/sign-off on program materials, indicating a universal need for contextualized, official, and interactive delivery models.

### Message bank review & revision

#### Content development and outcome mapping

In response to the site’s expressed priorities and needs, the project team revised the pre-workshop program structure, modules and messages, making modifications for trial sites as requested (see S5 Appendix for details). Nonetheless, it was agreed that the ratio of original/novel messages should be kept at 75%/25% to ensure fidelity to the original intent and focus of the program.

As outlined earlier, the total message bank included two main message groups, i.e. A) General Messages, and B) Disease-specific messages (major and minor). The Disease-specific messages comprised 4 major program streams (i.e. for Atrial Fibrillation, Heart Failure, Heart Attack, Implanted device) and 2 minor program streams (i.e. Rheumatic Heart Disease, Spontaneous Coronary Artery Dissection). The complete message bank was then mapped to the intervention outcomes to ensure that every message aligned with trial objectives. Examples of messages mapped to programs, topics and outcomes are outlined in Table 2.

**Table 2.** CardioCharge program message bank summary with examples and outcome mapping.

| **Program** | **Topic** | **Message example** | **Outcomes** |
|---|---|---|---|
| **Base**<br>(104 messages) | General Heart Health<br>(24 msgs) | High blood pressure & cholesterol can damage your heart & blood vessels [Name]. It's good to track your numbers and discuss these with your doctor at you regular check. CardioCharge team | Risk Factor Control, Health Literacy |
|  | Smoking<br>(24 msgs) | The health benefits of quitting smoking start immediately and increase over time. Lung benefits are immediate and lowering your heart disease risk occurs within a year. To learn more: [URL] CardioCharge team | Risk Factor Control, Health Literacy |
|  | Physical Activity<br>(24 msgs) | Regular exercise helps lower blood pressure, cholesterol and weight. It also boosts heart strength, mood, and reduces stress. Learn more about its benefits: [URL] CardioCharge team | Risk Factor Control, Health Literacy |
|  | Heart Healthy Diet (24 msgs) | Hi [Name], make sure you eat 5 serves of veggies and 2 serves of fruit every day. One serve is an apple or ½ cup cooked veggies. See more examples: [URL] | Risk Factor Control, Health Literacy |
|  | Other<br>(8 messages) | Hi [Name], do you know how to measure your blood pressure at home? Learn more at: [URL] CardioCharge team | Risk Factor Control, Health Literacy, Self-efficacy |
| **Condition-specific** (52 messages) | Atrial Fibrillation (13 msgs) | Atrial fibrillation (AF) is when the heart beats irregularly and often faster than normal. It can cause your heart to get bigger and pump less efficiently. This video explains how AF affects the heart: [URL] CardioCharge team | Health Literacy |
|  | Heart Failure (13 msgs) | Signs of heart failure worsening can include chest tightness, getting breathless with walking short distances, or lying flat and needing more pillows to sleep. These should prompt a medical review. CardioCharge team. | Self-efficacy |
|  | Heart Attack (13 msgs) | It's important to know the warning signs of a heart attack [Name]. These include chest pain, shortness of breath, feeling sweaty or generally unwell, and can look like anxiety or indigestion. Put this poster on your fridge as a reminder: [URL] CardioCharge team | Health Literacy, Self-efficacy |
|  | Implanted device (13 msgs) | Have you received your device ID card? If not, you can contact the company directly or speak to your device team. Having this important info on hand makes it easier for you to stay safe when you're travelling. CardioCharge team. | Health Literacy, Self-efficacy |
| **Additional topics** | Rheumatic Heart Disease (5 msgs) | Has it been 3 weeks since your last BPG injection? Remember—the bacteria that cause RHD can make valve disease worse. Book in with your clinic today. Cardiocharge team. | Health Literacy, Self-efficacy |
|  | Spontaneous Coronary Artery Dissection (5 msgs) | Most people with Spontaneous Coronary Artery Dissection recover without stents or surgery. Treatment helps the artery heal and prevent recurrence. Common medicines include beta blockers, aspirin, or clopidogrel. Your doctor will tailor your care. Learn more: [URL] Cardiocharge Team | Health Literacy, Self-efficacy |

#### Message scheduling

The 26-week messaging schedule for both the intervention and control arms were defined (Fig 3). Both trial arms would receive the administrative messages, i.e. invitation to participate and consent, reminders, welcome message (including a recorded video message from site department head) and letter, and the exit message.

**Fig 3.**
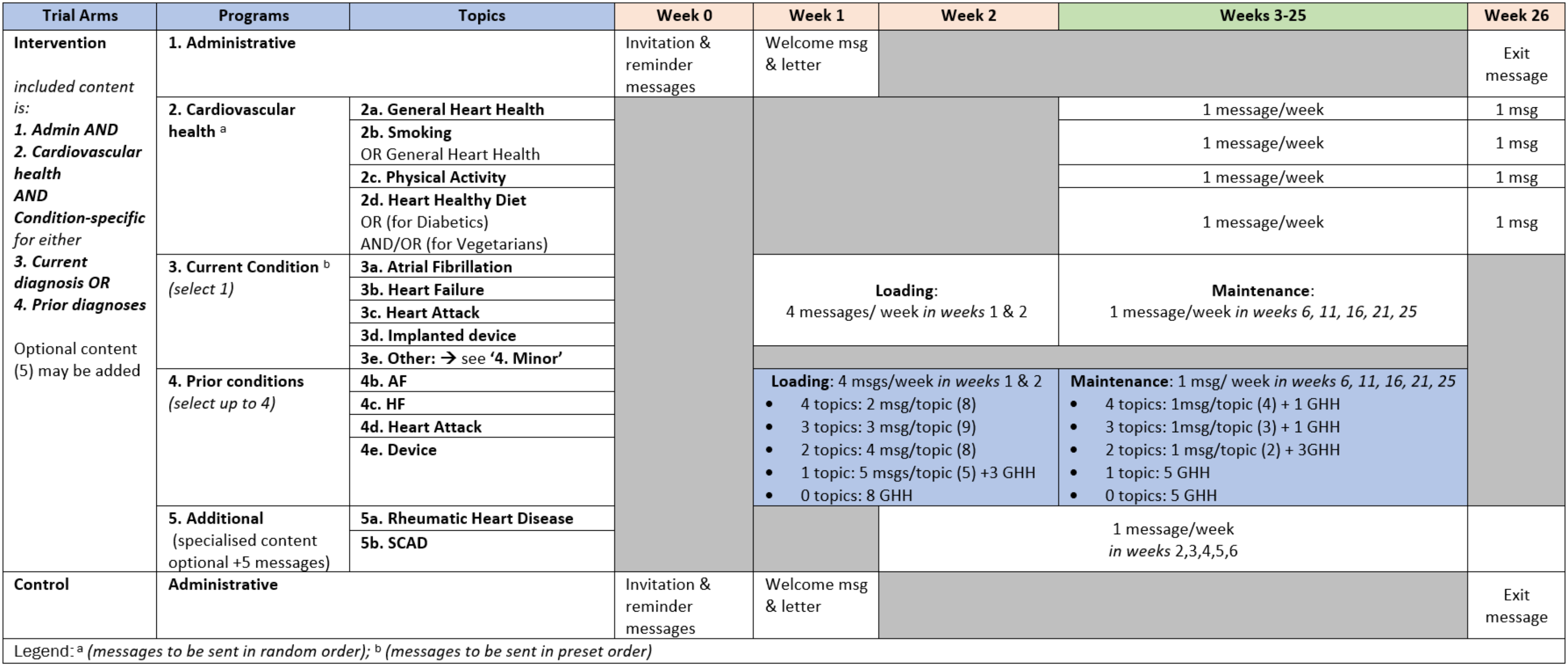
CardioCharge trial programs and messaging schedule

The intervention group received 4 additional message programs:, as follows:

- Program 2 (General) was compulsory and non-modifiable; and
- Either of the disease-specific programs MUST be selected: i.e. program 3. Current condition OR 4. Prior condition; and,
- Program 5 (Additional) is optional (S6 Appendix).

In response to workshop and consumer feedback, the intervention group’s messages were also deliberately structured as follows: a) In the immediate post-discharge period, patients were to receive ONLY disease-specific messaging across the first two weeks, followed by; b) general maintenance messages distributed across the following 24 weeks, with intermittent disease-specific messages. Complete intervention description is reported in S7 Appendix.

### Stakeholder testing and validation

#### Baseline characteristics

We recruited a total of 30 consumers aged >18 years from the community in the general population and 25 patients attending cardiac services with a heart condition (S8 Appendix). In the general population, 35% were males (9/25) and the mean age was 35 (13) years. Of the general population, 7·2% had self-reported heart condition (2/28). In the patient population, 72% were male (18/25) and the mean age was 58 (18) years. Of the patient population, 36% reported having heart disease (9/25), 8·0% had heart failure (2/25), 16% had a heart attack (4/25), 20% had atrial fibrillation (5/25), 16% had rheumatic heart disease (4/25), 8·0% had arrhythmia (2/25), and 28% had cardiac surgery (7/25).

The general population were more likely to be younger (35(13) years versus 58(18) years), have higher tertiary education (96%, 27/28 versus 68%, 17/25), and be female (35%, 2/26 versus 72%, 18/25). The patient population were more likely to smoke (0%, 0/27 versus 5/25, 20%) and be diagnosed with a heart condition (2/28, 7·1% versus 22/25, 88%).

#### Consumer review feedback

From a total of 281 messages across base and major condition-specific banks, 125 messages were selected and randomly divided into surveys for consumer review – comprising 73 base messages and 52 major condition-specific messages. Base messages were randomly divided into three surveys, with 22 to 24 messages per survey instrument, each of which was completed by at least seven participants. Condition-specific messages were randomly divided into four surveys, with 30-32 messages per survey instrument, each of which was completed by at least six participants.

Of the 125 messages reviewed in the patient population, 29 were flagged as having conflicting responses (>14% disagree and/or > 29% neutral and/or <50% agree) or significant feedback on message content. In the general population, 43 messages were flagged as having conflicting responses/significant feedback on message content. Eight messages were flagged by both consumer groups. Of the total flagged, 26 (9 from general, 17 from patient population) required review by health counsellors, of which seven required further revisions.

Qualitative feedback (free text) among consumers (patients and general population) indicated that the main areas of revision required were tonality, message content, and usefulness. Reviewers asked for plainer language (e.g. “Try to not use complex words such as perseverance and explain any medical terms”), for information to be given in the message rather than behind a link (e.g. “I don’t like messages that tell people to follow a link to find more information… summarise the tips in the text message?”), and for practical rather than conceptual content (e.g. “pictures and examples of low GI foods they can choose… rather than …too much conceptual knowledge, e.g. calculating GI”). One reviewer flagged a message whose purpose was unclear (“I assume this is about smoking, but this is not mentioned in the message”), prompting revision of the message’s opening ‘hook’. (See S9 Appendix for more detail).

### Operationalisation

#### Translation

Participant materials (including baseline and follow up surveys) were translated into several of the most prevalent languages in the PHN areas of participating sites (e.g., Chinese, Arabic, Hindi, Tagalog, Vietnamese, etc.) Message translation was handled by Sylaba Translations. Firstly, they parsed the English messages through enterprise level machine translation software. The messages were then sent to translators for review ensuring accuracy, consistency and preservation of message context.

#### Programming to the digital text messaging engine/system

DigiCuris is the platform which enables TMI for patients. By utilising algorithms, DigiCuris can personalise content based on patient responses from the baseline survey, with responses transferred from REDCap to DigiCuris via an application programming interface.

Patients could be enrolled either by a health administrator uploading a patient list to DigiCuris (triggering an invitation text message) or by scanning a QR code; both routes direct the patient to a landing page linking to the REDCap consent and baseline survey, with enrolment completed once both are submitted.

#### Site-based trial localisation processes

Project and site teams together reviewed all essential study activities required at the site level with hands-on simulation of the recruitment process. Site teams were also provided a study operations manual outlining all trial-related processes, and a DigiCuris manual detailing how to upload and monitor the digital platform. As an important part of localising the CardioCharge program, each head of participating cardiology departments was requested to record an introduction video to be sent to all participants as part of their welcome message.

## Discussion

This study demonstrates how a structured co-design and implementation-informed process can support the development of a scalable, post-discharge cardiovascular digital health intervention that remains responsive to local context. Consistent with contemporary implementation science guidance, the CardioCharge program was intentionally designed to balance fidelity to an evidence-based core intervention with flexibility to accommodate variation across populations, services, and health system capacity.

The pre-design context mapping revealed substantial heterogeneity across sites in terms of demographic composition, cardiovascular disease burden, health literacy, and service accessibility. These differences necessitated adaptations beyond superficial tailoring. For example, metropolitan sites prioritised multilingual resources and culturally diverse content, while regional and rural sites emphasised connectivity constraints, culturally safe ATSI engagement, and practical barriers such as transport and medication access. These findings reinforced the importance of early stakeholder engagement to identify implementation barriers that are often invisible in centrally designed interventions.

The co-design workshops functioned not only as content refinement exercises but also as implementation planning forums. Bringing sites together enabled peer learning, “network weaving,” and consensus-building around feasible adaptations. Importantly, adaptations were governed by predefined rules—such as maintaining a 75% core message ratio—to preserve intervention integrity. This structured flexibility aligns with emerging guidance on adaptive interventions within hybrid trials.

Several adaptations were particularly salient for implementation. Locally branded Head-of-Department welcome videos enhanced legitimacy and engagement while requiring minimal deviation from core content. Modular message scheduling allowed sites to prioritise disease-specific education in the immediate post-discharge period, addressing cognitive overload and patient anxiety. Two-way messaging capability, although not uniformly implemented, was consistently identified as a desired feature, highlighting future opportunities for adaptive trial extensions.

Consumer testing further strengthened the intervention by improving message readability, tone, and perceived usefulness, particularly among patients with lower health literacy. This iterative refinement underscores the value of embedding end-user feedback into digital intervention development rather than treating it as a post hoc validation step.

Several limitations should be acknowledged. Consumer testing was conducted at a single site (Westmead Hospital), and while it sought to include diverse participant groups, this may not fully represent the demographic diversity of all trial sites. The project team developed the predecessor program and leads the trial, which may have limited how far feedback departed from the original content; workshop discussions were captured by facilitator notes rather than audio recording.

## Conclusion

The CardioCharge co-design process demonstrates that national-scale post-discharge cardiovascular digital interventions can be both standardised and context-responsive. An implementation-informed approach can enhance acceptability, feasibility, and scalability of digital cardiovascular interventions across diverse health system contexts.

By systematically engaging clinicians, consumers, and site stakeholders, we developed a modular, culturally appropriate, and implementation-ready text messaging program that preserves fidelity while accommodating local needs. This approach strengthens the likelihood of effective uptake across diverse hospital settings and populations. The methods described provide a pragmatic and replicable model for future hybrid effectiveness–implementation trials seeking to scale digital health interventions within complex health systems.

## Acknowledgements

We thank the site investigators, cardiologists and clinical trial coordinators at the participating CardioCharge sites who completed the pre-design questionnaire, took part in the co-design workshop and reviewed the localised programme modules. We are grateful to the subject experts who advised on specialist content, and to the consumer groups who reviewed messages for readability and cultural appropriateness. We also thank the patients and community members who reviewed the messages.

## Declarations

### Author contributions

MAG contributed to conceptualisation, methodology, formal analysis, investigation, data curation, visualisation, project administration, writing – original draft, and writing – review & editing.

OA contributed to investigation, software, data curation, formal analysis, validation, and writing – review & editing.

AP contributed to investigation, software, data curation, validation, formal analysis, and writing – review & editing.

RS contributed to investigation, software, project administration, and writing – review & editing.

ABI contributed to investigation, software, data curation, project administration, and writing – review & editing.

JC contributed to investigation, software, and writing – review & editing.

CKC contributed to conceptualisation, methodology, supervision, funding acquisition, resources, and writing – review & editing.

All authors made a substantial contribution to the conception or design of the study or to the acquisition, analysis, or interpretation of the data; drafted the work or revised it critically for important intellectual content; approved the final version submitted for publication; and agree to be accountable for all aspects of the work in ensuring that questions related to the accuracy or integrity of any part of the work are appropriately investigated and resolved. MAG and CKC had full access to all study data and take responsibility for the integrity of the data and the accuracy of the analysis.

### Data availability

“De-identified consumer survey data (Likert responses and free-text comments per message) and the workshop site-summary data underlying Table 1, Table 2 and S8–S9 Appendices are available in [S10 Data / repository name and DOI]. Site-level operational information and workshop notes that could identify participating sites or individuals cannot be shared publicly under the conditions of ethics approval (WSLHD HREC 2024/ETH02397); requests for access may be directed to the Westmead Applied Research Centre or the WSLHD Research Office, subject to HREC approval.

## Supporting Information Captions

S1 Appendix. Pre-design questionnaire

S2 Appendix. Similarity testing procedure

S3 Appendix. Demographics, CVD indicators & risk factors, and co-morbidities for PHNs of participating trial sites

S4 Appendix. Workshop proforma

S5 Appendix. Pre-workshop program and modifications considered for CardioCharge Trial sites

S6 Appendix. Rules for customising the CardioCharge messaging schedule

S7 Appendix. Template for Intervention Description and Replication (TIDieR) Checklist

S8 Appendix. Demographics of consumer review populations

S9 Appendix. Qualitative feedback from consumers

## References

1. Hall AK, Cole-Lewis H, Bernhardt JM. Mobile text messaging for health: a systematic review of reviews. Annu Rev Public Health. 2015;36(1):393–415.

2. Tam HL, Wong EML, Cheung K, Chung SF. Effectiveness of Text Messaging Interventions on Blood Pressure Control Among Patients With Hypertension: Systematic Review of Randomized Controlled Trials. JMIR Mhealth Uhealth. 2021;9(9):e24527.

3. Scott-Sheldon LA, Lantini RC, Jennings EG, Thind H, Rosen RK, Salmoirago-Blotcher E, et al. Text messaging-based interventions for smoking cessation: a systematic review and meta-analysis. JMIR Mhealth Uhealth. 2016;4(2):e49.

4. Redfern J, Tu Q, Hyun K, Hollings MA, Hafiz N, Zwack C, et al. Mobile phone text messaging for medication adherence in secondary prevention of cardiovascular disease. Cochrane Database Syst Rev. 2024;3(3):CD011851.

5. Spohr SA, Nandy R, Gandhiraj D, Vemulapalli A, Anne S, Walters ST. Efficacy of SMS Text Message Interventions for Smoking Cessation: A Meta-Analysis. J Subst Abuse Treat. 2015;56:1–10.

6. Fjeldsoe BS, Marshall AL, Miller YD. Behavior change interventions delivered by mobile telephone short-message service. Am J Prev Med. 2009;36(2):165–73.

7. Cheung NW, Redfern J, Thiagalingam A, Hng T-M, Islam SMS, Haider R, et al. Text messaging support for patients with diabetes or coronary artery disease (SupportMe): protocol for a pragmatic randomised controlled trial. BMJ Open. 2019;9(6):e025923.

8. Shariful Islam SM, Chow CK, Redfern J, Kok C, Rådholm K, Stepien S, et al. Effect of text messaging on depression in patients with coronary heart disease: a substudy analysis from the TEXT ME randomised controlled trial. BMJ Open. 2019;9(2):e022637.

9. Dawson J, Campbell KL, Craig JC, Tong A, Teixeira-Pinto A, Brown MA, et al. A Text Messaging Intervention for Dietary Behaviors for People Receiving Maintenance Hemodialysis: A Feasibility Study of KIDNEYTEXT. Am J Kidney Dis. 2021;78(1):85–95.e1.

10. Middleton T, Constantino M, McGill M, D’Souza M, Twigg SM, Wu T, et al. An Enhanced SMS Text Message-Based Support and Reminder Program for Young Adults With Type 2 Diabetes (TEXT2U): Randomized Controlled Trial. J Med Internet Res. 2021;23(10):e27263.

11. Cheung NW, Blumenthal C, Smith BJ, Hogan R, Thiagalingam A, Redfern J, et al. A pilot randomised controlled trial of a text messaging intervention with customisation using linked data from wireless wearable activity monitors to improve risk factors following gestational diabetes. Nutrients. 2019;11(3):590.

12. Marschner S, Chow C, Thiagalingam A, Simmons D, McClean M, Pasupathy D, et al. Effectiveness of a customised mobile phone text messaging intervention supported by data from activity monitors for improving lifestyle factors related to the risk of type 2 diabetes among women after gestational diabetes: protocol for a multicentre randomised controlled trial (SMART MUMS with smart phones 2). BMJ Open. 2021;11(9):e054756.

13. Dawson J, Howell M, Howard K, Campbell KL, Craig JC, Tong A, et al. Cost-effectiveness of a mobile phone text messaging program (KIDNEYTEXT) targeting dietary behaviours in people receiving haemodialysis. J Hum Nutr Diet. 2022;35(5):765–73.

14. Sheahen B, Laranjo L, Trivedi R, Shaw T, Chow C. Implementation Evaluation of a Post-Discharge Cardiovascular SMS Support Program—The HeartHealth Program. Heart Lung Circ. 2024;33:S385.

15. Sheahen B, Marschner S, Min H, Thiagalingam A, Pryce D, Denniss R, et al. Implementation and Impact of Postdischarge Support of Cardiovascular Patients Using Text Messages The HeartHealth Program. JACC Adv. 2025;4(9):102017.

16. Sheahen B, Marschner S, Min H, Thiagalingam A, Sivagangabalan G, Kovoor P, et al. Effect of a cardiovascular post discharge sms support program on healthcare utilisation-the hearthealth program. Eur Heart J. 2024;45(Supplement_1):ehae666.3568.

17. Ricci-Cabello I, Bobrow K, Islam SMS, Chow CK, Maddison R, Whittaker R, et al. Examining Development Processes for Text Messaging Interventions to Prevent Cardiovascular Disease: Systematic Literature Review. JMIR Mhealth Uhealth. 2019;7(3):e12191.

18. Bird M, McGillion M, Chambers EM, Dix J, Fajardo CJ, Gilmour M, et al. A generative co-design framework for healthcare innovation: development and application of an end-user engagement framework. Res Involv Engagem. 2021;7(1):12.

19. Weir A, Presseau J, Kitto S, Colman I, Hatcher S. Strategies for facilitating the delivery of cluster randomized trials in hospitals: A study informed by the CFIR-ERIC matching tool. Clin Trials. 2021;18(4):398–407.

20. Van Spall HG, Desveaux L, Finch T, Lewis CC, Mensah GA, Rosenberg Y, et al. A guide to implementation science for phase 3 clinical trialists: designing trials for evidence uptake. J Am Coll Cardiol. 2024;84(20):2063–72.

21. Stensland KD, Sales AE, Damschroder LJ, Skolarus TA. Applying implementation frameworks to the clinical trial context. Implement Sci Commun. 2022;3(1):109.

22. Thakkar J, Barry T, Thiagalingam A, Redfern J, McEwan AL, Rodgers A, et al. Design Considerations in Development of a Mobile Health Intervention Program: The TEXT ME and TEXTMEDS Experience. JMIR Mhealth Uhealth. 2016;4(4):e127.

23. McDonagh TA, Metra M, Adamo M, Gardner RS, Baumbach A, Böhm M, et al. 2023 Focused Update of the 2021 ESC Guidelines for the Diagnosis and Treatment of Acute and Chronic Heart Failure. Eur Heart J. 2023;44(37):3627–39.

24. Joglar JA, Chung MK, Armbruster AL, Benjamin EJ, Chyou JY, Cronin EM, et al. 2023 ACC/AHA/ACCP/HRS Guideline for Diagnosis and Management of Atrial Fibrillation: A Report of the American College of Cardiology/American Heart Association Joint Committee on Clinical Practice Guidelines. Circulation. 2024;149(1):e1–e156.

25. Brieger D, Amerena J, Attia J, Bajorek B, Chan KH, Connell C, et al. National Heart Foundation of Australia and the Cardiac Society of Australia and New Zealand: Australian Clinical Guidelines for the Diagnosis and Management of Atrial Fibrillation 2018. Heart Lung Circ. 2018;27(10):1209–66.

26. Brieger D, Cullen L, Briffa T, Zaman S, Scott I, Papendick C, et al. National Heart Foundation of Australia & Cardiac Society of Australia and New Zealand: Comprehensive Australian Clinical Guideline for Diagnosing and Managing Acute Coronary Syndromes 2025. Heart Lung Circ. 2025;34(4):309–97.

27. Atherton JJ, Sindone A, De Pasquale CG, Driscoll A, MacDonald PS, Hopper I, et al. National Heart Foundation of Australia and Cardiac Society of Australia and New Zealand: Guidelines for the Prevention, Detection, and Management of Heart Failure in Australia 2018. Heart Lung Circ. 2018;27(10):1123–208.

28. Heidenreich PA, Bozkurt B, Aguilar D, Allen LA, Byun JJ, Colvin MM, et al. 2022 AHA/ACC/HFSA Guideline for the Management of Heart Failure: A Report of the American College of Cardiology/American Heart Association Joint Committee on Clinical Practice Guidelines. Circulation. 2022;145(18):e895–e1032.

29. Abellán-Perpinán J-M, Sánchez-Martínez F-I, Martínez-Pérez J-E, Martínez-Gabaldón E. Healthy nudges: exploring their variability, limitations, and future challenges. Gac Sanit. 2025;39 Suppl 1:102468.

30. Social Health Atlases of Australia [Internet]. Torrens University Australia. 2024 [cited 2026]. Available from: https://phidu.torrens.edu.au/current/data/sha-aust/phn_lga_parts/phidu_data_phn_lga_aust.xlsx.

